# Learning from phenotypic effects improves variant scoring

**DOI:** 10.64898/2026.12.17.26370755

**Authors:** Eva Holtkamp, Shubhankar Londhe, Anna Starovoit, Merit Zoë Back, Thibault Bechtler, Brian Clarke, Oliver Stegle, Julien Gagneur

**Author notes:** These authors contributed equally to this work (Eva Holtkamp, Shubhankar Londhe).

## Abstract

Variant scores are trained on clinical labels, allele frequencies or functional assays. We show that phenotypic effect estimates of variants from a population biobank provide a direct and competitive training signal. The resulting score, PERLoF, expresses a coding variant’s effect relative to loss of one gene copy, leads population, clinical and experimental benchmarks and, scaled by gene constraint, improves prioritizing alleles causing rare diseases.

## Main

Scoring the impact of genetic variants on human traits is a central challenge in genetics, with implications for clinical diagnostics^1^, gene discovery^2,3^, and drug target prioritization^4–6^. Current variant scores integrate various sources of evidence, but differ in how they define variant impact, and each definition has limitations. Models trained on variants reported by clinical laboratories^7,8^ are biased toward diagnostic guideline recommendations and well-studied disease genes^9–11^. Deep mutational scans^12,13^ measure assay-specific readouts that may not translate to human phenotypes^14^. Contrasts of rare and common variants^15–17^ are confounded by gene constraint and mutability^18^. Association significance with human traits^19^ depends on carrier counts, not only on effect size.

Population-scale sequencing and deep phenotyping now provide high-impact variants in almost every protein-coding gene^20,21^ and a direct readout of variant effects: the phenotypes of the individuals who carry them^22^. These data have been used to learn gene impairment^23^ and to benchmark variant scores^14^, but phenotypic effect estimates have not been used as a training target.

Here, we asked whether estimates of variant effects on human phenotypes provide a competitive training objective for variant scoring. To this end, we introduce PERLoF (Phenotypic Effect Relative to Loss-of-Function), which expresses a variant’s effect as a fraction of the effect of losing one functional copy of its gene on the same trait (Fig. 1a). This separates a trait-independent variant score from the gene-to-phenotype effect, so that a single model can pool noisy estimates across all genes and traits. It also anchors the score to an intrinsically interpretable scale, where 0 indicates no phenotypic effect and 1 corresponds to the typical effect of predicted loss-of-function (pLoF) variants, defined by LOFTEE high-confidence calls^24^.

**Figure 1.**
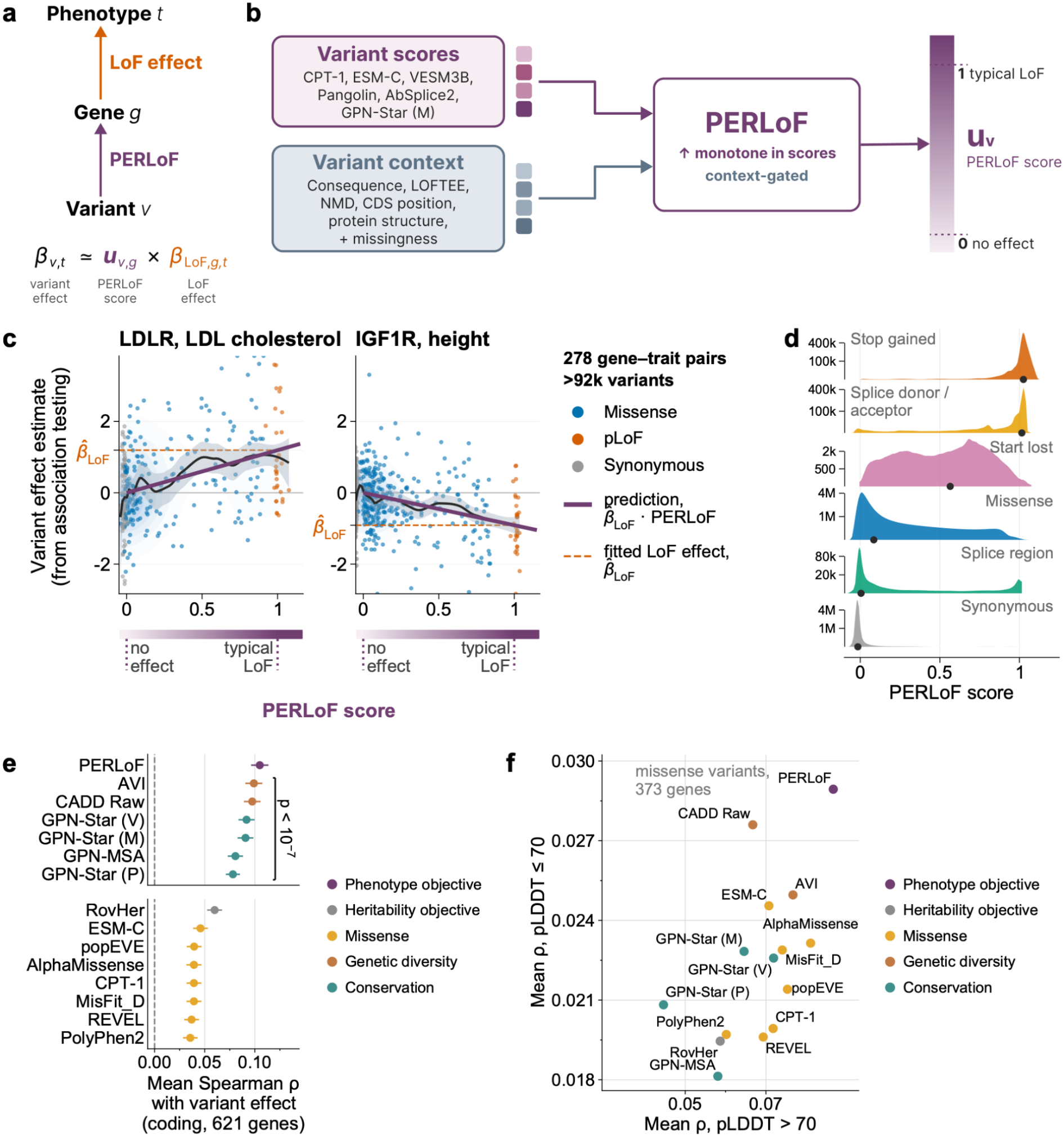
PERLoF scores coding variants relative to loss of function by learning from phenotypic effects. **a**, PERLoF concept. The effect of a heterozygous variant on a trait is modelled by its PERLoF score multiplied by the effect of losing one functional copy of the affected gene on the same trait. **b**, PERLoF model architecture. **c**, Training data examples. Scatter plot of variant effect estimate from association testing (Genebass^22^, y-axis) versus PERLoF score (x-axis) for singleton variants of two example training gene-trait pairs: *LDLR* with LDL Cholesterol levels, and *IGF1R* with body height. Dashed orange lines indicate 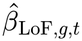, the fitted LoF effect of the gene-trait pair, a PERLoF model parameter initialized at the mean Genebass effect estimate of the pair’s singleton pLoF variants (Methods). The purple line shows the prediction 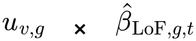. Shading indicates a two-dimensional kernel density estimate. Non-parametric fit (LOESS, black line) and 95% confidence ribbon (grey). **d**, Distribution of PERLoF scores for all possible coding SNVs, by variant consequence. Each SNV was assigned to the first matching class in the order stop-gained, splice donor or acceptor, start-lost, missense, splice region, synonymous. Histograms use a bin width of 0.01 and a square-root scale for the number of variants; dots mark medians. Variants in training genes were scored by the cross-fitted model that held out their gene. **e**, Performance of variant scores at ranking ultra-rare coding SNVs (allele count ≤ 20) within genes by their effects on quantitative traits: Spearman correlation between score and effect estimate, averaged over the 621 UKBBGym^14^ gene-trait pairs. PERLoF outperforms every other score (two-sided paired Wilcoxon signed-rank test, Bonferroni-corrected, *P* < 10^−7^). Scores that do not cover all coding variants (missense-only scores and RovHer) are shown for reference in the lower block; variants without a score were assigned that score’s neutral value. Error bars: 1.96 × s.e.m. across gene-trait pairs. Colors denote the training objective, with missense-only scores in yellow. **f**, Same analysis as in **e** restricted to missense variants, comparing performance outside confident structured protein regions (y-axis; AlphaFold pLDDT ≤ 70) versus inside (x-axis; pLDDT > 70) across the 373 UKBBGym gene-trait pairs with more than 50 variants in both categories.

PERLoF is a global model of coding variant effects, shared across all genes and traits, that integrates missense, splicing, and conservation-based variant scores with annotations of the variant’s consequence and context, and lets the contribution of each score depend on that context (Fig. 1b, Supplementary Fig. 1). None of the input features were trained on allele frequencies or ClinVar pathogenicity, so that any gain can be attributed to the phenotypic training signal.

We trained PERLoF on single-variant effect estimates from Genebass^22^, using data from 394,841 UK Biobank exomes. Genebass^22^ is restricted to coding variants, defined as variants with a coding consequence or a LOFTEE annotation, covering synonymous, missense, and pLoF SNVs and indels (Methods). We restricted training to quantitative gene-trait pairs with a significant burden association, considering for each gene its most strongly associated trait and all its singleton coding variants: 92,427 variants across 259 genes and 70 traits. We restricted training to singletons to mitigate potential systematic biases in variant effect estimates arising from correlations between variants. Despite the greater statistical uncertainty of individual singleton effect estimates, including variants with allele counts of up to 50 did not improve predictive performance (Supplementary Fig. 2). Figure 1c illustrates the model fit for two gene-trait pairs.

The PERLoF score is the mean prediction of an ensemble of four models. Training genes were split into five folds, and each variant of a training gene was scored by ensembles trained without that gene’s fold, whereas all other genes were scored by ensembles trained on all training genes, so that no variant is scored by a model trained on its gene. We provide precomputed scores for all possible coding SNVs (Data availability), facilitating the comparison of variants across consequence classes on a common scale (Fig. 1d). Across all possible coding SNVs, a typical missense variant was predicted to have about a tenth of the effect of a pLoF variant (median 0.09), and a typical start-lost variant about half (median 0.57), consistent with partial rescue from alternative start codons. A small subset of missense variants (0.6%) reached the full pLoF effect.

When ranking coding SNVs within genes by their effects on quantitative phenotypes, PERLoF achieved the highest Spearman correlation across the 621 gene-trait pairs from UKBBGym^14^ (ρ = 0.105; Fig. 1e). The attainable correlation is bounded by the sampling noise of variant effect estimates. It significantly outperformed all other scores, including the next-best, AVI^17^ and CADD^25^ (ρ = 0.099, and 0.098, respectively; *P* < 10^−7^ for each). Moreover, PERLoF achieved the highest Spearman correlation with the effect estimates of missense variants in the UKBBGym benchmark, both within and outside confident structured protein regions (Fig. 1f), showcasing the advantages of aggregating signals from various models and taking variant context into account.

Although trained exclusively on quantitative traits, PERLoF also captured variation in disease risk. For example, the effect estimates (log odds ratios) of *BRCA2* variants for family history of breast cancer increased with PERLoF score and approached the mean pLoF effect estimate near a score of 1 (Fig. 2a). Across 112 gene-disease pairs, PERLoF had the highest mean Spearman correlation with log odds ratios for ultra-rare coding SNVs (Fig. 2b).

**Figure 2.**
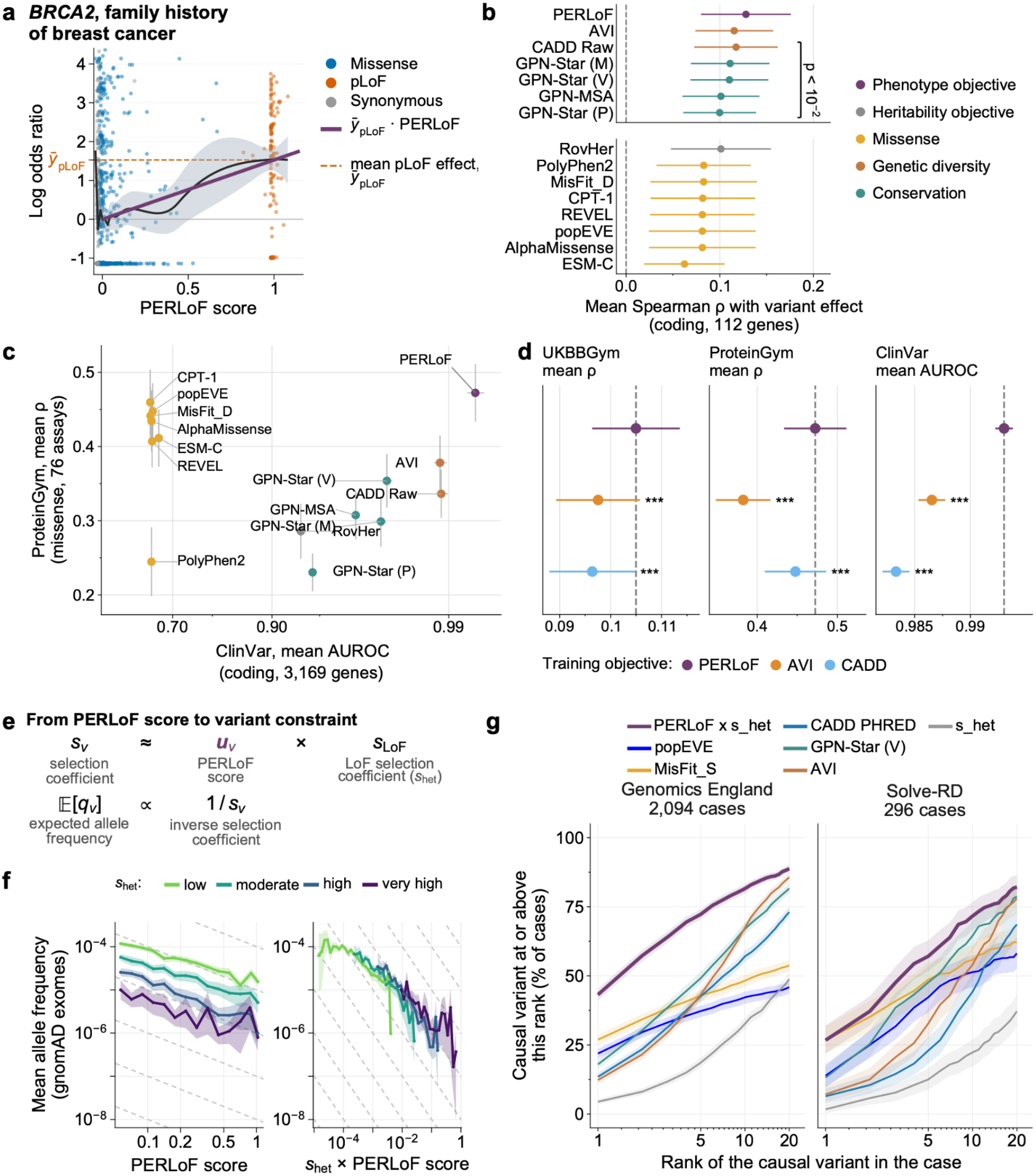
PERLoF ranks coding variants better than existing variant scores on disease risk, experimental, and clinical benchmarks. **a**, Application to a disease trait. Effect estimates (log odds ratio) of *BRCA2* variants on the trait ‘family history of breast cancer’ versus PERLoF score (*n* = 2,038 ultra-rare coding variants with allele counts between 2 and 20). The dashed orange line indicates the mean pLoF effect estimate of the gene-disease pair. The purple line shows the estimate of variant effects obtained by scaling the mean pLoF effect estimate with the PERLoF score. Non-parametric fit (LOESS, black line) and 95% confidence ribbon (grey). **b**, Mean per-gene Spearman correlation between variant scores and effect estimates (log odds ratios) for ultra-rare coding SNVs across 112 gene-disease pairs (allele count ≤ 20). Variants without a score were assigned the neutral value of the score (Methods). PERLoF outperforms all other scores except AVI (two-sided paired Wilcoxon signed-rank test, Bonferroni-corrected, *P* < 10^-2^). Missense-only scores and RovHer, which do not score all coding variants, are shown for reference (lower block). Error bars: 1.96 × s.e.m. across gene-disease pairs. Color indicates missense-only scores (yellow) and training objective otherwise. **c**, Mean Spearman correlation with 76 human deep mutational scanning assays from ProteinGym (missense variants; *y-*axis) against mean per-gene AUROC for separating ClinVar pathogenic and likely pathogenic from benign and likely benign coding SNVs across 3,169 genes (*x-*axis). Colors, error bars, and missing scores as in (**b**). **d**, Performance of PERLoF compared with the same architecture trained on the AVI or CADD training objective. Dashed lines show PERLoF performance. Error bars, mean ± 1.96 × s.e.m. across units. Two-sided paired Wilcoxon signed-rank test versus PERLoF. Bonferroni-corrected \**P* < 0.05, \*\**P* < 0.01, \*\*\**P* < 0.001; n.s., not significant. **e**, Variant constraint model. We model the selection coefficient against heterozygous coding variants by scaling the gene-level selection coefficient against heterozygous LoF variants (*s*_LoF_, also denoted *s*_het_^40^) by the PERLoF score. Under mutation-selection balance, the expected allele frequency of strongly selected variants is inversely proportional to their selection coefficient, for a given mutation rate (second equation). This relationship allows us to assess our model using population allele frequencies. **f**, Mean gnomAD exome allele frequency of all possible coding SNVs with PERLoF score > 0.05 against PERLoF (left) and PERLoF × *s*_het_ (right), stratified by *s*_het_ (equal bin width on the log scale). Bands: 95% bootstrap CI over genes. The dashed lines mark inversely proportional relationship between allele frequency and PERLoF × *s*_het_. **g**, Left: Cumulative percentage of 2,094 cases from the Genomics England 100,000 Genomes Project with a single heterozygous causal coding SNV whose causal variant is ranked at or above a given rank (x-axis) among all rare coding SNVs from the case (Methods). Bands: 95% bootstrap CI over cases (1,000 bootstrap replicates). Right: Same analysis for 296 cases of the Solve-RD cohort.

Existing scores face a trade-off between resolution and breadth. Missense specialist models such as CPT-1^12^, trained on deep mutational scanning (DMS) data, best rank variants within proteins by their DMS-measured effects (ProteinGym^26^), but cannot score other variant classes. Broad-coverage scores such as AVI and CADD score all coding variants and better separate pathogenic from benign coding ClinVar^27^ SNVs within genes, but resolve missense effects less finely (Fig. 2c). PERLoF does both: despite using neither DMS measurements nor clinical labels as training targets, PERLoF significantly outperformed all other scores in ClinVar (mean per-gene AUROC of 0.993 across 741,850 SNVs in 3,169 genes, next best: CADD, 0.989; two-sided paired Wilcoxon signed-rank test across genes, Bonferroni-corrected *P* < 10^−85^) and achieved the highest mean Spearman correlation in ProteinGym (ρ = 0.47), on par with CPT-1 (*P* = 0.30) and significantly above all other scores (paired Wilcoxon test across assays, Bonferroni-corrected *P* < 10^−5^).

PERLoF’s performance could stem from its inputs, its architecture or its training signal. To tease these apart, we held inputs and architecture fixed and changed only the training objective, retraining the same model on two established binary objectives: rare versus common variants (the AVI objective) and simulated versus human-derived variants (the CADD objective). Training on phenotypic effects outperformed both on UKBBGym, ClinVar, and ProteinGym (Fig. 2d), despite using less than half as many coding variants (92,427 versus 212,946 and 280,559, respectively). The choice of training variants mattered less: within the phenotype objective, singletons performed as well as or better than variants with higher allele counts (Supplementary Fig. 2). The training signal, rather than the inputs or architecture alone, therefore contributes to PERLoF’s advantage.

Diagnosing severe rare diseases in the absence of a candidate gene requires comparing variant impact across genes, whereas PERLoF scores variants within genes. A measure of a variant’s fitness effect is its selection coefficient, defined as one minus its relative reproductive fitness. Since PERLoF expresses a variant’s effect as a fraction of the effect of losing one functional copy of its gene, we asked whether scaling PERLoF by gene-level selection coefficients against heterozygous loss-of-function alleles (*s*_*het*_) approximates selection coefficients for coding variants (Fig. 2e). Other scores are instead designed to be comparable across genes by construction. Under strong purifying selection, mutation-selection balance predicts that, for a given mutation rate, the expected allele frequency is inversely proportional to the selection coefficient. Stratifying genes into four logarithmically spaced bins of *s*_*het*_, we found that mean allele frequency decreased approximately inversely with PERLoF within each stratum (Fig. 2f, left). Each stratum followed a separate curve as a function of PERLoF alone, but the four curves collapsed onto a single one when PERLoF was multiplied by the gene-level selection coefficient (Fig. 2f, right). Mean allele frequency was approximately inversely proportional to the resulting constraint-scaled PERLoF score, flattening at low values, consistent with a transition to the nearly neutral regime. Together, these results suggest that the proportionality to loss-of-function effects learned from quantitative traits extends to selection coefficients, supporting PERLoF × *s*_*het*_ as a proxy for variant-level selection coefficients and hence as a measure of variant deleteriousness comparable across genes.

We next tested whether PERLoF × *s*_*het*_ could prioritize causal variants in rare-disease cohorts. For each case with a single heterozygous causal variant (dominant cases), we ranked all rare coding SNVs (minor allele frequency < 0.1%) carried by that individual using PERLoF × *s*_*het*_ and compared to CADD, AVI, GPN-Star^28^, popEVE^29^, and MisFit_S^30^, all of which score variants on a scale comparable across genes by construction. PERLoF × *s*_*het*_ ranked the causal variant first in 43% of 2,094 Genomics England^31^ cases, substantially outperforming the next best method (26%, as MisFit_S) and in the top five in 72% (next best: GPN-Star Vertebrate, 49%; Fig. 2g, left). Across 296 Solve-RD^32,33^ cases, it matched the best alternative method at rank one (MisFit_S, 27%) and outperformed all other methods at higher rank cutoffs, placing the causal variant in the top five at 57% (MisFit_S, 49%; Fig. 2g, right).

In summary, our results establish human phenotypic effect estimates from large biobanks as an effective training signal for variant scoring. The resulting score, PERLoF, relates to and extends existing approaches in several ways. Like MisFit^30^, PERLoF separates variant-to-gene and gene-to-phenotype effects, but uses phenotypic effects rather than fitness to learn variant impact. Combining PERLoF with gene-level selection coefficients provides a proxy for variant-level selection coefficients, complementing recent population-genetic approaches^30,34^. The common loss-of-function scale of PERLoF across genes and traits provides natural weights for allelic-series tests of dose-response relationships^4,35,36^. Moreover, because PERLoF does not use allele frequency as a training target or input, it can complement allele frequency evidence in clinical variant interpretation^1,37^.

PERLoF is primarily designed to score variants that impair gene function, whereas accurately capturing gain-of-function effects may require alternative training targets^38^. As a cohort of largely healthy volunteers, rare deleterious variants in UK Biobank are mostly observed in heterozygous carriers, precluding the modeling of dominant and recessive effects. Currently restricted to coding variants, PERLoF could be extended using individual-level whole-genome and phenotype data^21^ to score regulatory variants relative to loss of function of their target genes. Finally, larger and more ancestrally diverse biobanks^39^ could broaden the spectrum of variants and phenotypes available for training.

## Methods

### Extracting variant effect estimates from Genebass

We used the Genebass single-variant and gene-level association results from 394,841 UK Biobank exomes^22^, which are adjusted for age, sex, and genetic principal components. Single-variant and gene-level results were downloaded from the public Google Cloud Storage bucket of Genebass (gs://ukbb-exome-public/500k/results/variant_results.mt and gs://ukbb-exome-public/500k/results/results.mt). Gene-level results were taken from the burden tests of three Genebass variant masks (pLoF, missense|LC, and pLoF|missense|LC).

For each gene-trait pair used for training or benchmarking (defined in the corresponding sections below), we extracted the single-variant results for all variants assigned to the gene. Genebass annotates variants with VEP v95 (GENCODE v29^41^). Genes were matched to Genebass by their GENCODE v29 symbol and coordinates and reported by Ensembl ID. Variants were identified by chromosome, position, reference, and alternative allele (GRCh38). For each variant *v* and trait *t*, we retained the variant effect estimate *y*_*v,t*_ (SAIGE BETA), its standard error SE_*v,t*_, *P*-value, and allele frequency. Because Genebass reports allele counts from a cohort-wide allele number, we computed a per-trait allele count as AC_*v,t*_=AF_*v*_ ·2*n*_*t*_, with *n*_*t*_ the number of individuals with a measurement of trait *t*. Throughout this study, allele counts are trait-specific, and singleton variants are defined with respect to the individuals phenotyped for the corresponding trait.

### Variant annotation

We annotated the Genebass variants and all possible SNVs in the exons (±100 bp) of all GENCODE 47 protein-coding genes. Variants were annotated using the Ensembl Variant Effect Predictor^42^ (VEP, version v113) against the GRCh38 reference assembly and GENCODE 47 gene models, with the LOFTEE^24^ plugin for loss-of-function variant classification. For each variant and each gene it overlaps, VEP selected a single transcript (--per_gene) using a custom priority order (biotype, mane_select, canonical, appris, tsl, ccds, rank, length, ensembl, refseq). Only protein-coding genes were retained.

VEP provided variant consequences on the selected transcript, gene, and protein coordinates, PolyPhen-2^43^ scores, and LOFTEE high- and low-confidence annotations. We additionally derived variant length, indel status (deletion or insertion), the relative position of the variant in the coding sequence (CDS position divided by CDS length), and, for start-lost SNVs, the distance to the next in-frame ATG relative to the CDS length (1 if there is none).

We computed additional annotations separately and merged them with the VEP output by variant identifier. GPN-MSA^44^ scores were retrieved by remote tabix from precomputed genome-wide scores. CADD v1.7^25^ raw and PHRED scores were retrieved the same way from the GRCh38 whole_genome_SNVs table for SNVs and the gnomad.genomes.r4.0 table for gnomAD indels. Precomputed AlphaGenome Variant Impact (AVI)^17^ and GPN-Star^28^ Vertebrate, Mammalian, and Primate scores were obtained for all SNVs.

For splicing, we used the maximum AbSplice2^45^ scores across tissues. We also used Pangolin^46^ delta scores, extracted from the precomputed AbSplice2 score files. Nonsense-mediated decay of stop-gain SNVs was annotated with NMDetective-AI and NMDetective-B+^47^, precomputed on the longest transcript of each gene. Precomputed missense variant scores comprised AlphaMissense^16^ pathogenicity, REVEL^7^, CPT-1^12^, popEVE^29^, MisFit_D and MisFit_S^30^, and VESM-3B^48^, for which we took the most damaging score over the gene’s transcripts. We computed ESM-C 600M^49^ wild-type-marginal log-likelihood ratios for all single amino-acid substitutions of the Ensembl canonical transcripts, matched on transcript, protein position, and both residues. RovHer scores^19^ were obtained from the genome-wide release (All_RovHer_Scores_final_80M.txt; Zenodo, doi:10.5281/zenodo.21908110).

Protein-domain membership was annotated for the Ensembl-canonical protein of each protein-coding gene using two sources: The Encyclopedia of Domains^50^ (TED) predicted structural-domain boundaries, and low-complexity domains obtained from LCD-Composer^51^. The protein positions of each variant were mapped to these domain intervals to produce binary indicators (structural domain, low-complexity domain). Per-residue structural confidence was also annotated using the AlphaFold2-predicted local distance difference test (pLDDT) scores (AlphaFold human proteome, v6^52^), with residues thresholded at pLDDT > 70 classified as confident structured regions.

Supplementary Table 1 lists which annotations are inputs of PERLoF. All other scores were used only as comparators. Missing comparator scores were set to the neutral value for that score (Supplementary Table 1). Missing PERLoF inputs were flagged with a binary missingness indicator and handled as described below.

Throughout this study, we define coding variants as variants with a coding consequence on the selected transcript (missense, synonymous, start-lost, stop-lost, stop-gained, start- or stop-retained, incomplete terminal codon, coding sequence, frameshift, in-frame insertion, in-frame deletion, or protein-altering variant) or with a LOFTEE high- or low-confidence call. Predicted LoF (pLoF) variants are defined as LOFTEE high-confidence (HC) variants, matching the variant classes for which Genebass reports single-variant results.

### The PERLoF model

#### A variant score learned from phenotypic effects

For a gene *g* associated with a trait *t*, we assume that the phenotypic effect of a heterozygous rare variant *v* in the gene can be approximated as

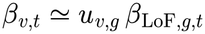

where *β*_LoF,*g,t*_ is the phenotypic effect of losing one functional copy of gene *g* on trait *t*, and *u*_*v,g*_ is the variant’s effect relative to this loss of function.

Let *y*_*v,t*_ denote a noisy estimate of *β*_*v,t*_ obtained from a single-variant association test. Effect estimates are standardized per trait before model fitting (see Training objective and set-up), so that LoF effects are expressed in trait-specific standard units. We model

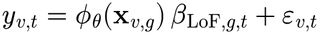

where *ε*_*v,t*_ captures both deviations from the multiplicative model and sampling error in the association effect estimate. PERLoF jointly estimates the gene-trait-specific LoF effects *β*_LoF,*g,t*_ and the parameters *θ* of a function *ϕ*_*θ*_ that maps the vector of input variant annotations **x**_*v,g*_ to the PERLoF score *u*_*v,g*_ = *ϕ*_*θ*_(**x**_*v,g*_). The LoF effects are needed only during training; scoring a variant, in any gene, requires only the trained network.

### PERLoF architecture

PERLoF uses 47 inputs **x**_*v,g*_ (Supplementary Table 1), which form three groups (Fig. 1b, Supplementary Fig. 1): six variant-effect scores **s** (Pangolin, AbSplice2, CPT-1, ESM-C, VESM-3B and GPN-Star Mammalian), the variant context **c**, comprising 17 VEP consequence indicators, LOFTEE HC and LC indicators, insertion and deletion indicators, TED-domain, low-complexity and pLDDT > 70 indicators, five continuous context features (relative CDS position, variant length, relative distance to the next in-frame start codon, NMDetective-AI and NMDetective-B+), and 12 missingness indicators **m**, flagging missing values of the six scores, the five continuous context features, and pLDDT. All continuous inputs were centered on their median and scaled by their interquartile range on the training variants, excluding filled-in missing values. Each variant-effect score in **s** was additionally oriented so that higher values indicate more damaging variants. Specifically, we computed the *i*-th sign *σ*_*i*_ as:

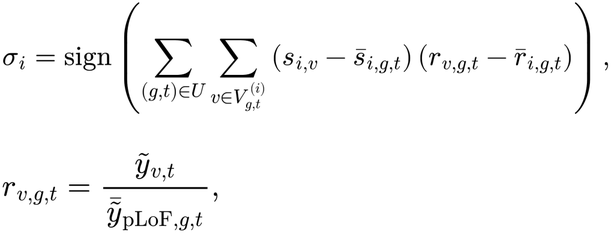

where *U* is the set of training gene-trait pairs, 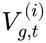 are the variants of pair (*g, t*) with an observed value of score *i*, 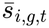 and 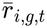 are the means over 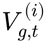, and 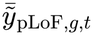 is the mean pLoF effect estimate of the pair (see Training data).

Finally, each oriented score was mapped to approximately [0, 1] as 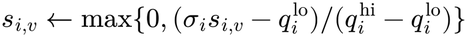, where 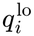 and 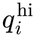 are the 0.1% and 99.9% quantiles of *σ*_*i*_*s*_*i*_ over the observed training values. Missing scores were set to 0, the most benign value. All transformation parameters were stored and used as fixed constants at inference.

From these inputs, PERLoF predicts variant effects using a neural network that is monotone in the variant-effect scores in every variant context, so that a more damaging input score never lowers the predicted effect, up to a small unconstrained correction (Fig. 1b, Supplementary Fig. 1):

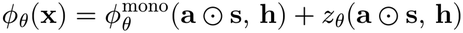

A context multi-layer perceptron (MLP) with four layers of 8 units, Gaussian Error Linear Unit (GELU) activation and dropout of 0.2 maps the pair (**c** ,**m**) to an embedding h∈ℝ^8^. The scores are multiplied element-wise by a positive gate a = softplus(**Γ**[**h**;**m**_*s*_]+**b**), where **m**_*s*_ are the missingness indicators of the six scores and Γ∈ ℝ^6×14^ and b ∈ℝ^6^ are learned parameters. Initializing Γ =0 and **b**=log(*e*−1) sets the gate to 1 for every score at the start of training, so that the weight of a score can depend on the variant’s context and on which scores are missing.

In the monotone part, the gated scores (**a**⊙**s**) pass through a score MLP with non-negative weights (one hidden layer of 32 units, output width 4) and then through a context-biased MLP with two hidden layers of 32 units. In each hidden layer of the context-biased MLP, the score path has non-negative weights, and the context embedding **h** is added through unconstrained weights. Its output layer has non-negative weights and no context input. All hidden layers of the score MLP and the context-biased MLP use a leaky hyperbolic tangent activation (*ψ*(ξ)= tanh(ξ)+0.05 ξ) with a slope of at least 0.05, so that no unit can saturate for every variant. Each hidden layer is followed by a dropout of 0.2. Because the gate is positive and does not depend on s, all weights on the score path are non-negative, all activations are increasing, and dropout only rescales by a non-negative factor, 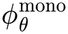 is non-decreasing in every oriented score. The output is not constrained to be non-negative. The correction *z*_*θ*_ (**a** ⊙ **s**,**h**) is an unconstrained MLP (one hidden layer of 16 GELU units) penalized in the training objective. It allows departures from monotonicity where supported by the data.

### Training data

We considered quantitative traits, defined as continuous traits measured in at least 80% of the Genebass cohort comprising 394,841 UK Biobank participants. From gene-trait pairs with a burden P ≤ 6.7 × 10^−7^ under any of the burden test masks (pLoF, missense|LC or pLoF|missense|LC), for each gene we kept the most significant trait under each mask. Selecting gene-trait pairs identified using pLoF and missense variants allowed the model to learn effects of both classes of variants on the same scale.

Of each pair, we used the trait-specific singleton variants (allele count 1) with a finite effect estimate and SE_*v,t*_>0. Because effects are modeled relative to the LoF effect of each pair, we kept only pairs with a robust LoF effect. Specifically, we required an absolute z-score of at least 3 for the inverse-variance-weighted mean effect of the pair’s pLoF variants with allele count 2–20,

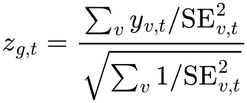

These variants are not used in training, so this check does not favor pairs whose singleton estimates are large by chance. We additionally required at least three singleton pLoF variants and an absolute mean standardized effect (standardization defined under Training objective and set-up) of the singleton pLoF variants 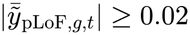. We retained 278 gene-trait pairs (259 genes, 70 traits; 92,427 unique singleton variants). Supplementary Fig. 2 compares other allele-count cutoffs.

### Training objective and set-up

Singleton standard errors were nearly constant within a trait but differed between traits (median 0.59–0.98 across traits), reflecting each trait’s residual variance after covariate adjustment and hence the scale of its effect Genebass estimates. To ensure that all traits contribute to the loss on a common scale, we computed

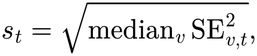

the median over the singleton variants of all genes significantly associated with trait *t* in Genebass, and used the standardized effect estimates 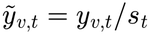.

A training unit is a gene-trait pair (*g,t*) with a set of singleton variants *V*_*g,t*_. Let *U* denote the set of training units. We jointly optimize the network parameters θ and the gene-trait-specific LoF effects *β*_*LoF,g,t*_ by minimizing the loss function

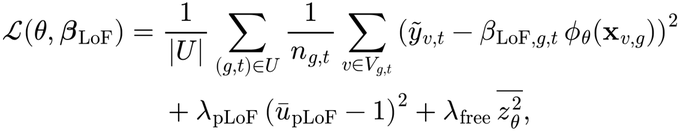

where *n*_*g,t*_=|*V*_*g,t*_|,

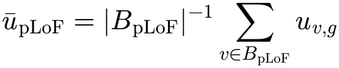

is the mean PERLoF score of the pLoF variants *B*_pLoF_⊆*B*, pooled across the pairs of the mini-batch *B*, and

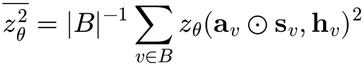

is the mean squared unconstrained correction over all variants of the mini-batch. The loss is evaluated per mini-batch, with *U* replaced by the gene-trait pairs of the batch, and *β*_*LoF,g,t*_ is in units of *s*_*t*_.

The LoF effect *β*_*LoF,g,t*_ is a free parameter for each training unit, initialized at the mean standardized effect estimate of the pair’s singleton pLoF variants, 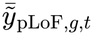, and held fixed for the first 100 epochs. Subsequently, it is optimized jointly with θ, without weight decay on the LoF effects. Because the multiplicative model identifies *ϕ*_*θ*_(X_*v,g*_) only up to a common scaling factor, the second term (λ_pLoF_=1) encourages the mean PERLoF score of pLoF variants in each batch to be 1. The normalization by *n*_*g,t*_ gives each gene-trait pair equal weight, irrespective of its number of variants. The third term (λ_free_=10) penalizes the magnitude of the unconstrained correction.

Models were trained with AdamW (learning rate 10^−3^, weight decay 0.01, gradient clipping at 0.5) for at least 500 and at most 2,000 epochs, with an exponential moving average of the weights (decay 0.995) used for validation and the final model. For early stopping and checkpoint selection, we held out the gene-trait pairs of 30% of the genes, stratifying genes within each trait by burden P-value to ensure a similar distribution of association significance in both sets. From epoch 200 on, we kept the checkpoint with the highest mean Pearson correlation across validation gene-trait pairs, computed within each pair between 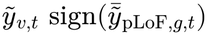 and *ϕθ*(**x**_*v,g*_), and training stopped after 50 epochs without improvement.

We trained *K*=4 models with the same training and early-stopping pairs that differ only in their random seed (initialization, dropout and mini-batch order), and defined the PERLoF score as the mean of their predictions:

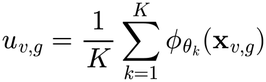

### Hyperparameter optimization

We chose the PERLoF architecture and training hyperparameters, described in Supplementary Table 2, based on three criteria evaluated on the training and validation genes: (i) stable convergence and agreement across the 4 random seeds (motivating leaky_tanh activation over standard tanh, which occasionally collapsed), (ii) variant-class calibration (agreement between the score-implied LoF effect and the mean pLoF effect across variant classes), and (iii) strong held-out validation correlation. To test whether hyperparameter tuning could improve on the model architecture, we ran a 187-trial search over 13 architectural and optimization hyperparameters using Optuna’s multivariate TPE sampler on a three-way gene split (60% training, 20% early stopping, 20% selection). Held-out validation Pearson correlation varied little across all 187 trials (0.263-0.268), showing no meaningful advantage over the chosen configuration.

### Computing PERLoF scores

To obtain out-of-fold predictions for the training genes, we performed five-fold cross-validation, stratifying genes within each trait by burden *P*-value to ensure a similar distribution of association significance across folds. The fold model was trained on all other genes, with a 70/30 inner split for early stopping as described above, and variants shared with genes from the held-out fold were not considered. A sixth model was trained on all training genes. Training gene variants were scored by the fold model that held out its gene. All other variants were scored by the model trained on all genes. Each of these six models was fitted with four random seeds (24 models in total), so that each PERLoF score *u*_*v,g*_ was the mean over an ensemble of four models. We precomputed PERLoF scores for all possible coding SNVs across all protein-coding genes (103.8 million variant-gene pairs).

### Variant score benchmarks

#### Benchmark data and scoring

All scores were oriented so that higher scores indicate greater deleterious effects. Every variant-level benchmark was evaluated per gene-trait pair (UKBBGym), deep mutational scanning assay (ProteinGym), or gene (ClinVar), and the metrics were averaged across these units, so that scores are compared on how well they rank variants within a gene rather than on how well they separate genes. The ClinVar and ProteinGym variant sets were obtained from UKBBGym^14^ and annotated as described in the variant annotation section. Every benchmark was restricted to coding variants. Missing scores were set to each score’s neutral value (Supplementary Table 1), so that a score that cannot rate a variant is penalized rather than dropped. Unless stated otherwise, error bars indicate 1.96 × s.e.m. across gene-trait pairs, assays, or genes. Variants of training genes were scored by the cross-fitted fold models (See subsection Computing PERLoF scores).

#### Correlations with variant effect estimates (UKBBGym)

We assessed the ability to rank variants by phenotypic effect as in UKBBGym^14^. Briefly, UKBBGym tested the count of ultra-rare (allele count ≤ 20) LOFTEE high-confidence pLoF variants per individual for association with 112 quantitative traits in 379,645 unrelated White British UK Biobank individuals with whole-genome sequencing data, using REGENIE^53^ on rank-based inverse-normal-transformed traits adjusted for covariates and polygenic background, and considered significant associations (FDR ≤ 0.05, Benjamini-Hochberg). Each pair was oriented by the sign of the Spearman correlation between pLoF status and carrier mean phenotype across the gene’s ultra-rare variants, and for each gene we kept the significant trait with the largest absolute correlation.

For these pairs, we retrieved the Genebass single-variant effect estimates and retained pairs with at least 100 ultra-rare coding SNVs (allele count ≤ 20 among the individuals phenotyped for the trait), yielding 621 gene-trait pairs (621 genes, 93 traits). Genebass effect estimates were oriented by the direction of each pair, so that variants with higher predicted impact were expected to be consistently aligned with higher trait values across all associations. For each gene-trait pair and each score, we computed the Spearman rank correlation between the variant scores and the oriented effect estimates across all ultra-rare SNVs in the gene, including those without a score value (set to their neutral value). A score constant within a pair was assigned a correlation of 0. Pairwise comparisons between PERLoF and each other score were performed using the two-sided Wilcoxon signed-rank test on Spearman correlations from shared gene-trait pairs. A comparison was called significant at *P* < 0.05 after Bonferroni correction for the number of scores.

For disease traits, we used binary traits (ICD-10 first occurrences, ICD-10 codes, and categorical traits, excluding medications) with at least 200 cases in Genebass. We kept gene-disease pairs with a burden *P* ≤ 6.7 × 10^−7^ in Genebass under any of the three burden masks and at least 10 variants with allele count ≤ 20 carried by cases. For each gene, we used its most significant remaining trait and oriented the pair by the sign of its burden effect. As for quantitative traits, a pair needed more than 100 variants with a value for every score, leaving 112 pairs of 112 genes and 86 traits. Pairwise comparisons between PERLoF and each score were performed as for the quantitative traits.

#### Deep mutational scanning data (ProteinGym)

Deep mutational scanning substitution scores for human proteins were downloaded on 2026-01-26 from ProteinGym^26^ (https://proteingym.org). Target genes were mapped to Ensembl gene identifiers using UniProt identifiers, against the UniProt human ID-mapping file and the Ensembl-canonical protein-coding gene set; ProteinGym assay names, which use non-standard UniProt entry-name tokens, were first translated using a UniProt-derived lookup table. Substitutions were matched to missense SNVs on gene, reference amino acid, protein position, and alternate amino acid. Each measured amino acid substitution was assigned to all SNVs that can cause it. Where an assay provided multiple readouts for the same variant, each readout was retained separately. For each assay and each score, we computed the Spearman correlation between variant scores and measured fitness, oriented such that a higher score corresponds to lower fitness. Only assays with more than 100 variants with a score from every tool were retained, resulting in 76 assays. The average correlations across the assays are reported. PERLoF was compared with other scores by a two-sided paired Wilcoxon signed-rank test across assays.

#### Per-gene AUROC on ClinVar

ClinVar variant pathogenicity labels were downloaded on 2026-03-15 (VCF, GRCh38) from ClinVar^27^. We defined the positive class as the Pathogenic and Likely Pathogenic coding SNVs, and the negative class as the Benign and Likely Benign coding SNVs. Variants matching neither label and variants matching both labels were excluded. Genes were retained only if they had at least 5 positive and 5 negative variants (3,169 genes). For each retained gene and each annotation tool, scores were ranked within the gene using average ranks (tied scores receive the mean of the ranks they span), and the area under the receiver operating characteristic curve (AUROC) was computed from the rank-sum identity, i.e.,

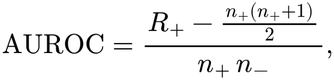

where *R*_+_ is the rank sum of the scores of the pathogenic variants, and *n*_+_ and *n*_−_ refer to the number of positive and negative variants, respectively. Per-gene AUROC values were averaged across genes to obtain one summary AUROC per score.

### Alternative training objectives

To separate the contribution of the training objective from that of the inputs and the model, we trained the PERLoF network on the classification objectives of AVI and CADD, keeping its inputs, architecture, and score orientations.

We modeled the class label *l*_*v*_∈ {0,1} of each variant as

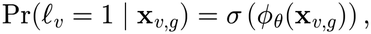

where σ is the sigmoid function, with *l*_*v*_=1 for rare variants (AVI objective) and for simulated variants (CADD objective), and we minimized the loss:

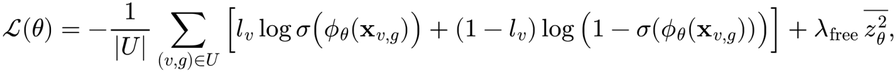

For the AVI objective, we followed the AVI training-data construction^17^variants observed in gnomAD v4.1 genomes (PASS, allele count > 0) were labeled as rare (*l*_*v*_=1) if their group-maximum filtering allele frequency (FAF95) was below 0.001 or undefined, and as common (*l*_*v*_=0) if it was between 0.001 and 0.999, and balanced between classes within the 96 trinucleotide substitution classes for SNVs and per InDel length (up to 10 bp), in ten resampled training sets. Unlike AVI, we restricted these variants to coding variants as defined above. Each training set contained about 213,000 variants. Models were trained on chromosomes 1, 4, 7, 8, 10, 13, and 15 and validated on chromosomes 2, 5, 11, 14, 17, 20, 22, and X. Chromosomes 3, 6, 9, 12, 16, 18, 19, and 21 were used neither for training nor for validation, following AVI. Models were trained with AdamW (learning rate 10^−3^, weight decay 0.01, gradient clipping at 0.5) and a batch size of 1,024, with a linear learning-rate warm-up over 75 steps followed by a decay with a factor of 0.99 every 300 steps. We kept the checkpoint with the highest validation area under the precision-recall curve (AUPRC) and stopped training after 150 epochs without improvement. The ensemble is the mean of *ϕ*_*θ*_ over the six models with the highest validation AUPRC among 50 runs (10 resampled training sets × 5 random seeds), at most one per training set.

For the objective of CADD, we used the coding variants from the CADD v1.7 GRCh38 training set of simulated and human-derived variants (about 281,000), validated on 10% of the genes, with the same optimization, checkpointing on the validation cross-entropy, and averaged the logits over four seeds.

### Allele frequency and selection

To assess how allele frequency depends with the PERLoF score, we used all coding SNVs with a PERLoF score above 0.05 and their gnomAD v4.1 exome allele frequency, counting SNVs not observed in gnomAD as 0. We measured gene constraint by the heterozygous selection coefficient against LoF variants, *s*_het_, using the GeneBayes posterior mean^40^. Genes were grouped by *s*_het_ into four bins of equal width on a log scale, labeled low (< 0.004), moderate (0.004-0.025), high (0.025-0.16), and very high (> 0.16) constraint. Within each group, SNVs were binned by log_10_ PERLoF score, or by log_10_(PERLoF × *s*_het_), in bins of 0.1, and we report the mean allele frequency over all possible SNVs (observed or not) in each bin. Bins with at least 2,000 SNVs from at least 20 genes are shown, with 95% confidence intervals from 500 bootstrap resamples of genes within each *s*_het_ bin. Genes without an *s*_het_ estimate were excluded.

### Rare disease variant prioritization

#### Genomics England data processing

We used data from the rare disease programme of the 100,000 Genomes Project (100kGP). Genotypes were taken from the Genomics England^31^ (GEL) AggV3 dataset, which aggregates germline variant calls of 138,406 genomes from the 100kGP, the NHS Genomic Medicine Service and COVID-19 cohort. Variants were extracted from the biallelic msVCF files, while multiallelic msVCF files were used for quality control. Variant identifiers were mapped between the biallelic and multiallelic files using the SiteQC files. We retained genotype calls with a genotype quality (GQ) ≥ 20 and read depth (DP) ≥ 10, with a reduced depth threshold of ≥ 5 for chromosome X in males. We used variant annotations as in this study, with the exception of Ensembl VEP (v115 instead of v113) and CADD (v1.6 instead of v1.7), as these were precomputed in the Genomics England Research Environment. We considered SNVs that were rare, defined as having a minor allele frequency (MAF) < 0.1% in each gnomAD subpopulation and across the AggV3 dataset. We restricted the analysis to cases classified as solved (case_solved_family = “yes”) in the Genomic Medicine Centre exit questionnaire, with exactly one reported heterozygous causal coding SNV that passed our QC filters. This resulted in a final dataset of 2,094 cases.

#### Solve-RD data processing

We used exome sequencing data from cases of the Solve-RD consortium^32,33^. Single-sample VCFs were derived from the Solve-RD gVCFs, lifted over from GRCh37 to GRCh38, and split into biallelic records. We applied the same variant QC and filtering criteria as in GEL (GQ ≥ 20, DP ≥ 10) and annotated variants with the variant-annotation pipeline described above. We considered rare variants with a minor allele count of at most 10 across the 20,937 solved and unsolved cases in Solve-RD and the same gnomAD allele frequency filter as in GEL. We analyzed solved cases with exactly one reported heterozygous causal coding SNV that passed the QC filters (296 cases).

#### Variant ranking

For each case, the candidate variants were coding SNVs that passed the above filters. We ranked these candidate variants by a variant score, oriented so that higher values indicate more deleterious variants. To combine PERLoF with gene constraint, we also ranked them by PERLoF × *s*_het_, using *s*_het_ of the gene overlapping the variant. Genes without an estimate were assigned the median across genes. For a variant overlapping several genes, we used its most deleterious *s*_het_ value. Variants with a missing score were ranked last, and tied variants were assigned the least favorable rank within each tied group.

## Data Availability

Precomputed PERLoF scores for all possible coding SNVs are available at https://zenodo.org/records/25091063. Code is available at https://github.com/gagneurlab/perlof. Genebass summary statistics are publicly available (gs://ukbb-exome-public/500k/results). Data from the National Genomic Research Library are available to approved researchers within the Genomics England Research Environment (https://www.genomicsengland.co.uk/research). Solve-RD data will be available from the European Genome-Phenome Archive under study EGAS00001003851, subject to approval by the Solve-RD Data Access Committee. ClinVar, ProteinGym and UKBBGym benchmark data are publicly available from their original sources.

https://github.com/gagneurlab/perlof

## Data availability

Data from the National Genomic Research Library (NGRL) used in this research are available within the secure Genomics England Research Environment. Access to NGRL data is restricted to adhere to consent requirements and protect participant privacy. Data used in this research include the aggregated germline variant calls (AggV3; GRCh38), restricted to 100,000 Genomes Project rare disease participants on the consented-individuals list dated 2026-09-24. Specifically, we used the biallelic and multiallelic multi-sample VCF (msVCF) files and the SiteQC files, the precomputed Ensembl VEP v115 and CADD v1.6 annotations, and participant information (sex and causal variants from the rare disease exit questionnaire from Main Programme data release v19, accessed through LabKey). Derived datasets include per-case tables of quality-controlled rare coding candidate SNVs with their variant scores and ranks for 2,094 solved cases with a single reported causal coding SNV. In accordance with the Genomics England Airlock Policy, only aggregate results (recall at *k* with bootstrap confidence intervals) were exported from the Research Environment.

Access to NGRL data is provided to approved researchers who are members of the Genomics England Research Network, subject to institutional access agreements and research project approval under participant-led governance. For more information on data access, visit: https://www.genomicsengland.co.uk/research

Raw data from the Solve-RD cohort will be available at the European Genome-Phenome Archive (https://ega-archive.org/datasets/) under the Solve-RD study EGAS00001003851, and can be accessed following approval from the Solve-RD Data Access Committee.

Precomputed PERLoF scores are available at https://zenodo.org/records/25091063.

## Code availability

Code used to train and evaluate the PERLoF model, and replicate the analysis in this study is available at https://github.com/gagneurlab/perlof.

## Author information

### Contributions

E.H. and S.L. conceptualized the study and performed the methodology, software development, formal analysis, investigation and visualization, and wrote the original draft and contributed to writing, reviewing and editing the final draft of the paper. M.Z.B performed the analysis in Genomics England (under supervision of S.L and E.H.). A.S. helped analyse and process the data. T.B., B.C., O.S., supported the analysis and discussion of the results. All authors read, revised and approved the manuscript. J.G. conceptualized the study and performed methodology and resource management; contributed to writing the original draft and writing, reviewing and editing the final draft of the paper; and was responsible for visualization, supervision, project administration and funding acquisition.

## Acknowledgements

We gratefully thank all involved patients with RDs and their families, as well as other contributors to Solve-RD.

We gratefully acknowledge the participants of the National Genomic Research Library (NGRL), whose contributions made this research possible. Secure access to the NGRL under project ID RR1233 was provided by Genomics England, which delivers the NGRL in partnership with NHS England, and is wholly owned by the UK Department of Health and Social Care. The NGRL contains participants’ health data collected by the NHS as part of their care, along with samples and data from their participation in research, for which fully informed consent has been obtained. This includes genomic and clinical data provided through the NHS Genomic Medicine Service, as well as data obtained through research studies, including the 100,000 Genomes Project and the Generation Study, both of which are delivered in partnership with the NHS, and from other research cohorts involving external collaborators.

This work was supported by the Initiative and Networking Fund of the Helmholtz Association in the framework of the Helmholtz AI project call (project DeepVar, ZT-I-PF-5-156), the Deutsche Forschungsgemeinschaft (DFG, German Research Foundation) via the project TRIUMPH - Tracking and Reconstructing Interactions to Understand the Missing Parts of Heritability (535971044 to A.S.), and the European Research Council (101118521, EPIC to J.G.). S.L. and E.H. were supported by the Helmholtz Association under the joint research school Munich School for Data Science - MUDS. S.L. was supported by the EMBO Scientific Exchange Grant (#12502). M.Z.B has received funding from the European Union’s Horizon Europe research and innovation program under grant agreement no. 101156595 (ERDERA). The IT infrastructure at the Chair of CMM (TUM) was co-funded by the Deutsche Forschungsgemeinschaft (DFG, German Research Foundation) under Project IDs 461264291 and 553375143. This work was supported through the Bavarian AI-Foundation Model Initiative (AI-Bay.eu), funded by the Bavarian State Ministry of Science and the Arts (StMWK).

## Ethics declarations

The Ethics Committee of the Technical University of Munich issued a statement of no objection regarding this study (reference #2025-263-S-KK).

This study was conducted in accordance with the Declaration of Helsinki.

The 100,000 Genomes Project was approved by the HRA Committee East of England - Cambridge South REC Ref 14/EE/1112. Data for the 100,000 Genomes Project is stored in the National Genomic Research Library, which was approved by the East of England Cambridge Central Research Ethics Committee REC ref 20/EE/0035.

The ethics committee of the University Hospital of Tübingen gave ethical approval for this work (ClinicalTrials.gov ID: NCT03491280, registered on 2018–04-06, https://clinicaltrials.gov/study/NCT03491280). Informed consent for data sharing, including indirect identifiers within Europe for research, was obtained from all recruited individuals in the Solve-RD cohort. All data submitters confirmed the code of conduct of RD-connect GPAP.

