## SupplementaryInformation for "Learning from phenotypic effects improves variant scoring"

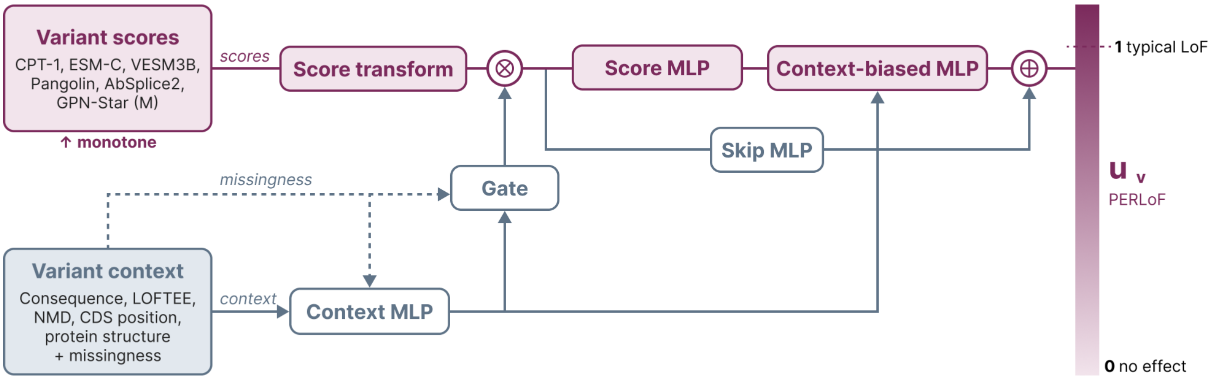



**Supplementary Fig. 1. PERLoF model architecture.** Six variant scores (CPT-1, ESM-C, VESM-3B, Pangolin, AbSplice2, and GPN-Star Mammalian (M)) are oriented, robustly scaled, transformed, and multiplied element-wise by a positive gate. The variant context (VEP consequence, LOFTEE, NMD predictions, relative CDS position, and protein structure and domain indicators) and the missingness indicators for all inputs are embedded by a context MLP. The gate is computed from this embedding and the missingness indicators of the scores, so that the weight of each score can depend on the variant context and on which scores are missing. The gated scores pass through a score MLP and a context-biased MLP, both with non-negative weights on the score path, which makes the output non-decreasing in every input score (monotone). The context embedding enters each hidden layer of the context-biased MLP through unconstrained weights. A heavily regularized, unconstrained skip MLP (the correction $z$, penalized in the training objective) is added to the monotone output. The output $φ$ is the PERLoF score, where 0 indicates no effect, and 1 indicates the effect of a typical LoF variant of the same gene. Layer sizes and training details are provided in the Methods.

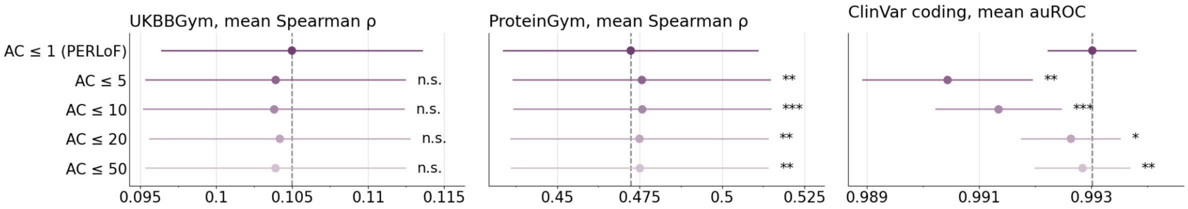


**Supplementary Fig. 2. Effect of the allele-count threshold of training variants.** PERLoF, trained on singleton variants (AC ≤ 1), compared with the same model trained on variants with allele count up to 5, 10, 20, or 50 in the same gene-trait pairs, with all other settings unchanged. Performance is shown as the mean per-gene Spearman correlation with effect estimates of coding variants across 621 UKBBGym gene-trait pairs (left), the mean Spearman correlation across 76 ProteinGym deep mutational scanning assays (missense variants; middle), and the mean per-gene AUROC on ClinVar coding variants across 3,169 genes (right). Dashed lines show PERLoF performance. Error bars, mean ± 1.96 × s.e.m. across units. Two-sided paired Wilcoxon signed-rank test versus PERLoF. Bonferroni-corrected *P*-values: *$P < 0.05$, **$P < 0.01$, ***$P < 0.001$; n.s., not significant (Methods).

**Supplementary Table 1 |** PERLoF inputs, comparator scores, and values assigned to missing annotations.

| Annotation | PERLoF input (group) | Comparator | Value for missing |
|---|---|---|---|
| **Variant-effect scores** | | | |
| Pangolin (max. Δ score) | Yes (s) | No | 0 |
| AbSplice2 (max. across tissues) | Yes (s) | No | 0 |
| CPT-1 | Yes (s) | Yes | 0 |
| ESM-C 600M (LLR) | Yes (s) | Yes | 0 |
| VESM-3B | Yes (s) | No | 0 |
| GPN-Star Mammalian (M447) | Yes (s) | Yes | 0.035 (median) |
| GPN-Star Vertebrate (V100) | No | Yes | −0.061 (median) |
| GPN-Star Primate (P243) | No | Yes | 0.346 (median) |
| GPN-MSA | No | Yes | −1.41 (median) |
| CADD v1.7 (raw) | No | Yes | 0.281 (median) |
| AlphaGenome Variant Impact (AVI) | No | Yes | 0.0009 (median) |
| AlphaMissense | No | Yes | 0 |
| REVEL | No | Yes | 0 |
| PolyPhen-2 | No | Yes | 0 |
| popEVE | No | Yes | 2.521 (max.) |
| MisFit_D | No | Yes | 0 |
| MisFit_S | No | Yes | 0 |
| RovHer | No | Yes | 0.122 (min.) |
| **Continuous context features** | | | |
| Relative CDS position | Yes (c) | No | 0 |
| Variant length | Yes (c) | No | 0 |
| Relative distance to next in-frame ATG | Yes (c) | No | 0 |
| NMDetective-AI | Yes (c) | No | −0.5 (NMD escape) |
| NMDetective-B+ | Yes (c) | No | −0.5 (NMD escape) |
| **Binary context indicators** | | | |
| VEP consequence indicators (17)[a] | Yes (c) | No | 0 |
| LOFTEE HC, LOFTEE LC (2) | Yes (c) | No | 0 (no call) |
| Insertion, deletion (2) | Yes (c) | No | Never missing |
| TED structural domain, low-complexity domain (2) | Yes (c) | No | 0 (no domain) |
| AlphaFold pLDDT ≥ 70 (1) | Yes (c) | No | 0 |
| **Missingness indicators** | | | |
| Missingness indicators (12) | Yes (m, c) | No | Never missing |

PERLoF uses 47 inputs: six variant-effect scores (s), their missingness indicators (m), and the variant context (c; 17 consequence, 2 LOFTEE, 2 indel, 3 protein-context indicators, 5 continuous features and 12 missingness indicators). Comparator: score shown as a comparator in the benchmarks (Figs. 1e,f and 2b–d; Fig. 2f only where stated). Value for missing: value assigned where a score or feature is undefined or unavailable for a variant, typically the score's neutral value (0 for log-likelihood ratios, probabilities and delta scores) or, for genome-wide scores, the median over all precomputed variants; for popEVE and RovHer the least deleterious observed value. [a] Frameshift, inframe deletion, inframe insertion, missense, protein altering, splice acceptor, splice donor, splice donor region, splice region, start lost, start retained, stop gained, stop lost, stop retained, synonymous, coding sequence and intron variant.

**Supplementary Table 2 |** PERLoF model architecture and training hyperparameters.

| Component | Hyperparameter | Chosen value |
| --- | --- | --- |
| Context MLP | Number of layers | 4 |
| Context MLP | Hidden units per layer | 8 |
| Context MLP | Activation | GELU |
| Context MLP | Dropout | 0.2 |
| Score gate | Gating function | $a = \text{softplus}(\Gamma[h; ms] + b)$ |
| Score gate | Parameters | $\Gamma \in \mathbb{R}6×14, b \in \mathbb{R}6$ |
| Score gate | Initialization | $\Gamma = 0, b = \log(e - 1)$ |
| Score MLP (monotone path, φθmono) | Hidden layers and units | 1 layer, 32 units |
| Score MLP (monotone path, φθmono) | Output width | 4 |
| Score MLP (monotone path, φθmono) | Activation | Leaky tanh, $\psi(\xi) = \tanh(\xi) + 0.05\,\xi$ |
| Score MLP (monotone path, φθmono) | Dropout | 0.2 |
| Context-biased MLP (monotone head, φθmono) | Hidden layers and units | 2 layers, 32 units each |
| Context-biased MLP (monotone head, φθmono) | Output layer | 1 unit |
| Context-biased MLP (monotone head, φθmono) | Activation | Leaky tanh, $\psi(\xi) = \tanh(\xi) + 0.05\,\xi$ |
| Context-biased MLP (monotone head, φθmono) | Dropout | 0.2 |
| Unconstrained skip MLP (zθ) | Hidden layers and units | 1 layer, 16 units |
| Unconstrained skip MLP (zθ) | Activation | GELU |
| Training objective | pLoF anchor penalty (λpLoF) | 1 |
| Training objective | Unconstrained skip penalty (λfree) | 10 |
| Training objective | Gene–trait LoF effect (βLoF,g,t) warm-up | 100 epochs |
| Optimization | Optimizer | AdamW |
| Optimization | Learning rate | 10−3 |
| Optimization | Weight decay | 0.01 |
| Optimization | Gradient clipping | 0.5 |
| Optimization | Mini-batch size | 16 gene–trait pairs |

| Component | Hyperparameter | Chosen value |
| --- | --- | --- |
| Optimization | Exponential moving average (EMA) | 0.995 decay |
| Training schedule | Training epochs | Min 500, max 2,000 |
| Training schedule | Early stopping and checkpointing | Patience 50 epochs (from epoch 200) |
| Ensembling and cross-fitting | Ensemble size (K) and cross-fitting | K = 4 seeds; 5-fold CV by gene |

Values correspond to the final PERLoF model $\varphi_\theta(\mathbf{x}) = \varphi_\theta^{\text{mono}}(\mathbf{a} \odot \mathbf{s}, \mathbf{h}) + z_\theta(\mathbf{a} \odot \mathbf{s}, \mathbf{h})$ described in the Methods. In the 187-trial hyperparameter sensitivity search (Optuna multivariate TPE sampler), 13 architectural and optimization hyperparameters were varied on a three-way gene split (60% training, 20% early stopping, 20% selection), while input features, training data, and external benchmarks remained fixed.
